# Rare noncoding variation in transcriptionally active enhancers are associated with autism

**DOI:** 10.64898/2026.11.28.26368962

**Authors:** Yingying Zhang, Yutong Zhu, Yiyang Jin, Jinjin Tian, Jiayang Sun, Jessica Qin Lin, Sagar R. Shah, Mauricio Paramo, Xiuqi Pan, Shan Dong, Stephan Sanders, Bernie Devlin, Kathryn Roeder, Haiyuan Yu

## Abstract

Although rare coding variants have been robustly associated with autism spectrum disorder (ASD), the contribution of rare noncoding variation remains unclear. Here, we mapped 80,326 active enhancer elements across brain tissues and cell types using nascent transcriptome profiling by PRO-cap, providing a higher-resolution and more functionally precise readout of active enhancers than conventional epigenomic annotations. By analyzing whole-genome sequencing data from 5,882 ASD families, we found that rare damaging variants in brain-active enhancers constitute a distinct class of noncoding variation associated with ASD risk. We then extended the TADA Bayesian framework to jointly model this noncoding variant class alongside established coding variant classes, identifying 66 additional ASD-associated genes. Leveraging the context-dependent nature of enhancer activity, we further resolved noncoding association signals across individual brain cell types. Finally, we integrated gene-level association signals using NetFlow3D, a 3D structurally-informed protein–protein interaction network propagation framework, identifying 13 significantly interconnected modules. These modules capture ASD-relevant processes spanning neuronal and synaptic function, neurodevelopment, and transcriptional regulation.

## Introduction

Autism spectrum disorder (ASD) is a highly heritable neurodevelopmental condition with a complex genetic architecture^1^. Over the past decade, large-scale whole-exome sequencing (WES) studies have robustly identified multiple classes of coding variants associated with ASD, including protein-truncating variants (PTVs), damaging missense variants, as well as copy number variants (CNVs) affecting one or more genes^2,3^. In contrast to the substantial progress in coding variant discovery, the contribution of noncoding variation to ASD has remained less conclusive.

For coding variants, efforts have extended beyond genetic data alone by incorporating protein-level information to refine variant interpretation. In particular, our previous studies have shown that missense mutations disrupting protein–protein interaction (PPI) interfaces are significantly enriched in ASD cases^4^, and PPI networks can be used to contextualize the functional consequence of these variants^5^. Collectively, these approaches have substantially advanced gene discovery and deepened our understanding of the molecular mechanisms underlying ASD-associated coding variation.

Rare noncoding variants are more challenging to interpret. Previous ASD whole-genome sequencing (WGS) studies attempted to mirror the coding-variant framework by grouping noncoding variants based on epigenomic-based annotations (chromatin accessibility, histone marks, TF binding, etc.) to delineate candidate regulatory elements. When tested category-by-category, none reached robust statistical significance^6,7^. Importantly, these findings leave open a critical question: does the apparent lack of noncoding association reflect a limited contribution of noncoding variation to ASD risk, or does it instead arise from insufficient specificity or resolution in regulatory annotation?

Recent advances in transcription-based regulatory element profiling provide a new opportunity to revisit this question. Accumulating evidence indicates that bidirectional transcription at distal elements (i.e., outside promoter-proximal regions) serves as a more specific and direct marker of active enhancers than epigenomic profiles^8,9^. By precisely mapping the transcription start sites (TSSs) of enhancer RNAs using nascent transcriptome assays, especially PRO-cap^10^, a series of studies–including ours–have delineated the regulatory sequence architecture within enhancer elements at high resolution^9,11,12^, enabling accurate definition of enhancer unit boundaries. Building on these principles, we previously developed a statistical framework for systematically identifying the basic units of active enhancers at base-pair resolution from nascent transcription profiles, achieving state-of-the-art sensitivity and specificity^13^. Leveraging this approach, we subsequently generated a comprehensive atlas of active enhancer elements across major human organ systems using PRO-cap, including diverse brain tissues and cell types^14^. This resource provides a refined functional framework for stratifying noncoding variants in ASD, thereby enabling a more precise evaluation of regulatory contributions to risk.

Leveraging this refined, transcription-based enhancer atlas, we revisited noncoding variation in ASD using whole-genome sequencing data from 5,882 ASD families, and identified significant enrichment of *de novo* mutations within active enhancer elements in the brain. We incorporated enhancer mutations as a new noncoding variant class into the Bayesian gene-discovery framework TADA^15,16^ alongside established coding variant classes, identifying 66 additional ASD-associated genes. Taking advantage of the cell-type-dependent activity of enhancers, we further resolved the noncoding contribution to each gene-level association across three major brain cell types, introducing an additional layer of biological resolution that links ASD risk genes to their underlying cellular contexts.

Despite these advances, evaluating individual genes independently remains limited in its ability to reveal the broader functional pathways and molecular systems through which genetic risk converges. To address this, we employed NetFlow3D, a 3D structurally-informed protein–protein interaction network propagation framework, to integrate gene-level association evidence from TADA. Importantly, the inclusion of noncoding contribution in TADA gene-level association evidence substantially enhanced network-level discovery, enabling the identification of 13 significantly interconnected modules—nearly twice as many as those identified using coding evidence alone. Together, these modules highlight ASD-relevant biological processes, including neuronal and synaptic function, neurodevelopment, transcriptional regulation, circadian rhythm, and cell cycle regulation.

## Results

### *De novo* noncoding mutations in active enhancers are associated with ASD

We analyzed WGS data of 5,882 ASD families to systematically identify both *de novo* and inherited variants through family-based study designs (Fig. 1a; Methods; Supplementary Table 1). To functionally interpret noncoding variants, we leveraged a transcription-based atlas of 80,326 active enhancers identified by PRO-cap in the brain, spanning brain tissues including the cerebral cortex and cerebellum, and brain cell types including iPSC-derived astrocytes and microglia, and the neuronal precursor cell line LUHMES (Fig. 1b; Methods; Supplementary Table 2 and 3).

**Fig. 1.**
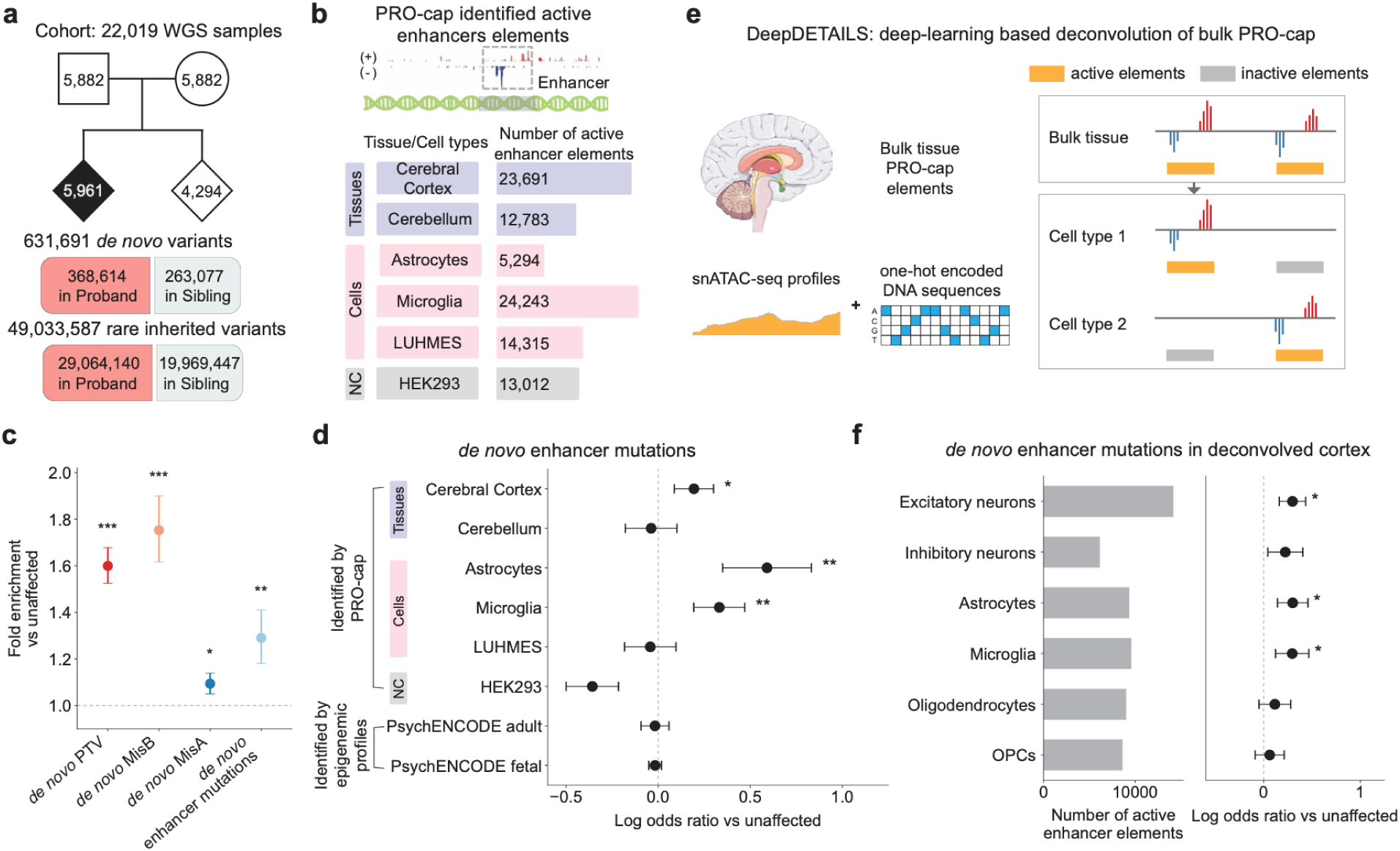
Enrichment of *de novo* mutations in transcriptionally active brain enhancer elements in ASD. (**a**) Whole-genome sequencing (WGS) cohort and summary of *de novo* and rare inherited variants. (**b**) Active enhancer elements identified by PRO-cap across tissues and cell types. The schematic above illustrates bidirectional transcription at active enhancers. Bars indicate the number of active enhancer elements identified in each tissue or cell type. NC, negative control. LUHMES, mesencephalic neuronal precursor cell line. (**c**) Fold enrichment of *de novo* variants across variant classes in probands relative to unaffected siblings. Shown are enrichments for protein-truncating variants (PTV), MisB (MPC ≥ 2), MisA (1 ≤ MPC < 2), and damaging enhancer mutations (CADD ≥ 12 for single-nucleotide variants; phyloP ≥ 2 or phastCons ≥ 0.5 for indels). The number of variants per individual was computed separately for probands and unaffected siblings, and fold enrichment was defined as the ratio of these values. Statistical significance was assessed using two-sided Fisher’s exact test on the corresponding 2×2 contingency table (*P < 0.05; **P < 0.01; ***P < 0.001). Error bars represent standard errors of the log-transformed fold enrichment under a Poisson model. (**d**) Log odds ratios of *de novo* enhancer mutations across sets of active enhancer elements. Analyses were restricted to ASD simplex families to minimize confounding from inherited variation. For each enhancer set, log odds ratios were computed using a 2×2 contingency table comparing the number of de novo variants within versus outside enhancer elements in probands and unaffected siblings. Error bars represent standard errors estimated using the delta method. Statistical significance was assessed using a one-sided Fisher’s exact test. (**e**) Schematic overview of DeepDETAILS, a deep-learning framework for deconvolving bulk PRO-cap signals to infer cell-type–resolved PRO-cap profiles, leveraging single-nucleus ATAC-seq data and one-hot encoded DNA sequences. (**f**) Number of active enhancers per cell type identified from deconvolved bulk cerebral cortex PRO-cap data (left) and corresponding log odds ratio for cell-type–resolved enhancer sets (right).

We first pooled the active enhancers identified across all brain tissues and cell types and found that *de novo* mutations within these enhancers are significantly enriched in ASD probands relative to unaffected siblings (Fig. 1c). The estimated effect size of enhancer mutations exceeds that of MisA variants (1≤MPC<2) but is smaller than that of MisB variants (MPC ≥ 2) and PTVs. Notably, prior large-scale WES studies have shown that MisA variants confer relatively modest risk, whereas MisB variants and PTVs are substantially more penetrant^2^. Second, analyzing each brain tissue and cell type separately revealed significant enrichment of *de novo* mutations in active enhancers from the cerebral cortex, astrocytes, and microglia, whereas no enrichment was observed in HEK293 cells, an embryonic kidney cell line used as a negative control (Fig. 1d). These findings indicate that the observed enrichment is specific to active enhancers in biologically relevant brain contexts rather than a general property of active enhancers. In contrast, enhancer annotations derived from conventional epigenomic profiles, including chromatin accessibility and histone modifications from the PsychENCODE adult brain dataset^17^ and the PsychENCODE fetal brain and cerebral organoid project^18^, showed no significant enrichment (Fig. 1d). Together, these results highlight the advantage of identifying active enhancers through nascent transcription using PRO-cap for detecting ASD-associated noncoding genetic signals.

To further resolve the cellular origins of the enrichment observed in cerebral cortex, we performed a deep-learning–based cell type deconvolution of bulk PRO-cap signals leveraging cerebral cortex single-cell ATAC-seq data together with DNA sequence context^19^, enabling active enhancers identified in the cortex to be assigned to specific cell types (Fig. 1e; Methods; Supplementary Table 4). The enrichment was primarily driven by active enhancers assigned to excitatory neurons, astrocytes, and microglia in the deconvolved cerebral cortex (Fig. 1f). This pattern is consistent with the enrichment identified directly from bulk PRO-cap profiles of astrocytes and microglia (Fig. 1d), as well as with previous ASD genetic studies^20,21^ reporting the strongest enrichment in excitatory neurons.

### Extending TADA to incorporate enhancer mutations expands ASD gene discovery and resolves noncoding association evidence across cell types

To improve ASD gene discovery, we extended TADA^15,16^, a Bayesian framework that integrates *de novo* and inherited variants across multiple functional classes, by incorporating enhancer mutations as an additional noncoding variant class alongside previously established coding variant classes^2^ (PTVs, MisB, MisA, deletions, and duplications) (Fig. 2a). Our extended TADA model incorporates (i) *de novo* and inherited enhancer mutations, (ii) variants observed in unaffected siblings, and (iii) enhancer–gene mapping based on genomic proximity and evolutionary constraint^22^ (Methods; Supplementary Table 5-7). Briefly, a prior risk factor is first estimated from the overall mutation burden in active enhancers. The model then computes an element-specific Bayes factor (BF) by comparing the observed and expected mutation rates within each element, and distributes the resulting BF across genes linked to that element. For each gene, contributions from all linked enhancer elements are then integrated into an enhancer-derived BF, which is combined with coding-region BF to generate an integrated gene-level measure of association across coding and noncoding variant classes.

**Fig. 2.**
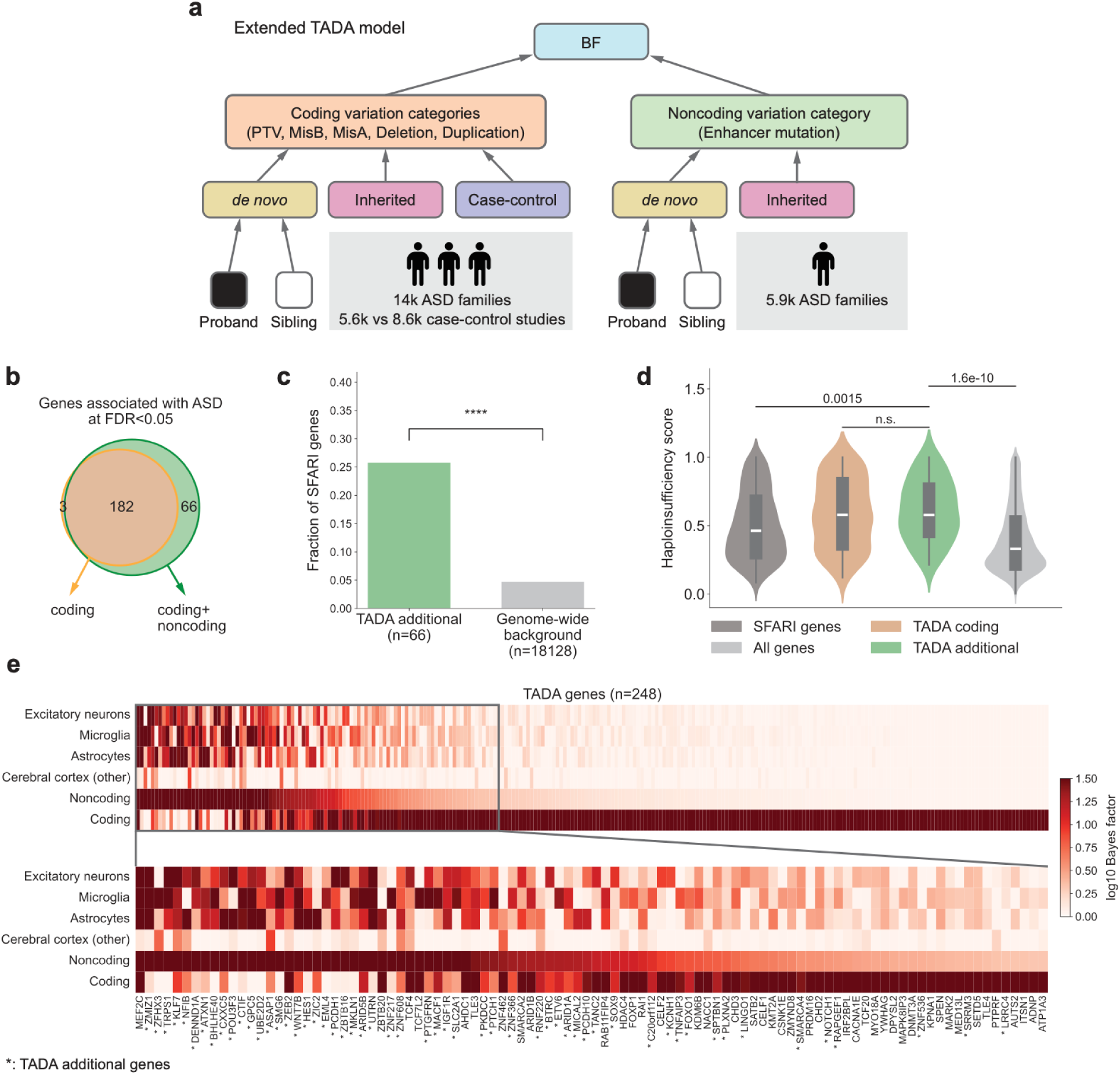
Gene-level integration of coding and noncoding variant classes and cell-type–resolved noncoding association evidence. **(a**) Schematic of the extended TADA framework integrating coding and noncoding variant classes. Evidence from *de novo*, inherited and case–control coding variation, together with *de novo* and inherited noncoding enhancer variation, was incorporated to compute Bayes factors (BFs) for gene-level association. Sample sizes for each analysis are indicated. (**b**) Genes associated with ASD at FDR < 0.05 identified by TADA coding-only analysis (left) and by the extended TADA model incorporating noncoding enhancer mutations (right). (**c**) Fraction of SFARI-curated ASD genes within the newly identified TADA additional genes (n = 66) compared to the genome-wide background (n = 18,128). Statistical significance was assessed by two-sided Fisher’s exact test (****P<0.0001). (**d**) Haploinsufficiency scores across gene sets. White horizontal lines represent the median, and thick gray boxes indicate the interquartile range. Statistical significance was assessed using a two-sided Mann-Whitney U test for the indicated pairwise comparisons shown above the plots. n.s., not significant. (**e**) Gene-level association evidence from coding and noncoding components for genes with TADA FDR < 0.05. Heatmap shows log10 Bayes factors contributed by coding variation, and by noncoding variation in enhancer elements active in each of the three cell types significantly associated with ASD in Fig. 1d-f. Genes are sorted in descending order by noncoding evidence, and the subset of genes with strong noncoding evidence (log10 noncoding Bayes factor > 0.3) is enlarged below. Asterisks denote genes additionally identified after incorporation of noncoding evidence.

We applied this extended TADA model to coding variants from a recent large-scale ASD WES study^2^ together with noncoding variants from our ASD WGS cohort. The two datasets differ substantially in scale: the WES study includes approximately threefold more family-based samples than the WGS cohort and an additional 14,188 case–control samples. The joint framework identified 248 ASD-associated genes at FDR < 0.05, recapitulating 182 of the 185 genes reported by the coding-only TADA analysis^2^ at the same threshold while identifying 66 additional candidate genes (Fig. 2b; Supplementary Table 8). Incorporating noncoding evidence strengthened support for genes implicated by coding variation and provided complementary information that enabled additional genes to reach statistical significance (Supplementary Fig. 1). These newly identified genes are significantly enriched for SFARI-curated ASD genes^23^ relative to genome-wide background, supporting their relevance (Fig. 2c). Furthermore, consistent with the elevated haploinsufficiency previously observed among ASD-associated genes^24^, the newly identified genes exhibit significantly higher haploinsufficiency^25^ than both the genome-wide background and SFARI-curated genes, with levels comparable to those of genes identified by the coding-only TADA analysis (Fig. 2d).

Moreover, incorporating enhancer mutations as a noncoding variant class introduces an additional dimension of information for ASD risk inference. Enhancer activity is highly context dependent, exhibiting distinct activation patterns across brain cell types. Leveraging this property, we computed enhancer-derived Bayes factors for each gene using active enhancers defined in individual cell types. This cell-type-resolved analysis revealed that noncoding association evidence in excitatory neurons, astrocytes, and microglia is broadly distributed across ASD-associated genes, with no single cell type consistently dominating across loci (Fig. 2e, upper panel). Notably, enhancers assigned to these three major brain cell types collectively account for the majority of noncoding association evidence, with comparatively limited additional evidence contributed by the remaining cerebral cortex enhancers not assigned to these cell types.

Focusing on ASD-associated genes with substantial noncoding evidence (log10 enhancer-derived Bayes factor > 0.3), we observed striking gene-specific patterns of cell-type contributions (Fig. 2e, lower panel). Some genes receive regulatory support from all three major brain cell types, including the previously reported ASD-associated gene MEF2C^2^, as well as the newly identified genes ZMIZ1 and UTRN. In contrast, other genes exhibit more restricted patterns of regulatory association. For example, TCF7L2 shows predominant noncoding association in microglia, ZIC2 and MICAL2 are primarily supported by astrocyte-specific enhancer mutations, whereas BTRC show the strongest enhancer-derived association in excitatory neurons. Together, these findings indicate that incorporating enhancer mutations not only improves statistical power for ASD gene discovery, but also provides an orthogonal layer of biological resolution by revealing the cellular origins of regulatory genetic risk.

### Network integration of coding and noncoding association evidence identifies significantly interconnected modules that highlight ASD-relevant processes

To investigate the convergence of individual ASD-associated genes on shared molecular pathways and neurodevelopmental processes, we next leveraged our 3D structurally–informed PPI network propagation framework, NetFlow3D^26^, to integrate gene-level association evidence from TADA and identify significantly interconnected modules (Fig. 3a; Methods). Unlike conventional PPI network analyses^27,28^ that rely solely on the topology of protein-protein interactions, NetFlow3D incorporates an additional layer of 3D structural information: it leverages disruptive *de novo* missense mutations mapped to protein interaction interfaces to guide the propagation of gene-level association evidence across physically interacting proteins (Supplementary Table 9). This is particularly relevant given prior evidence that damaging *de novo* missense mutations in ASD are enriched at 3D structural interfaces of interacting proteins^4^.

**Fig. 3.**
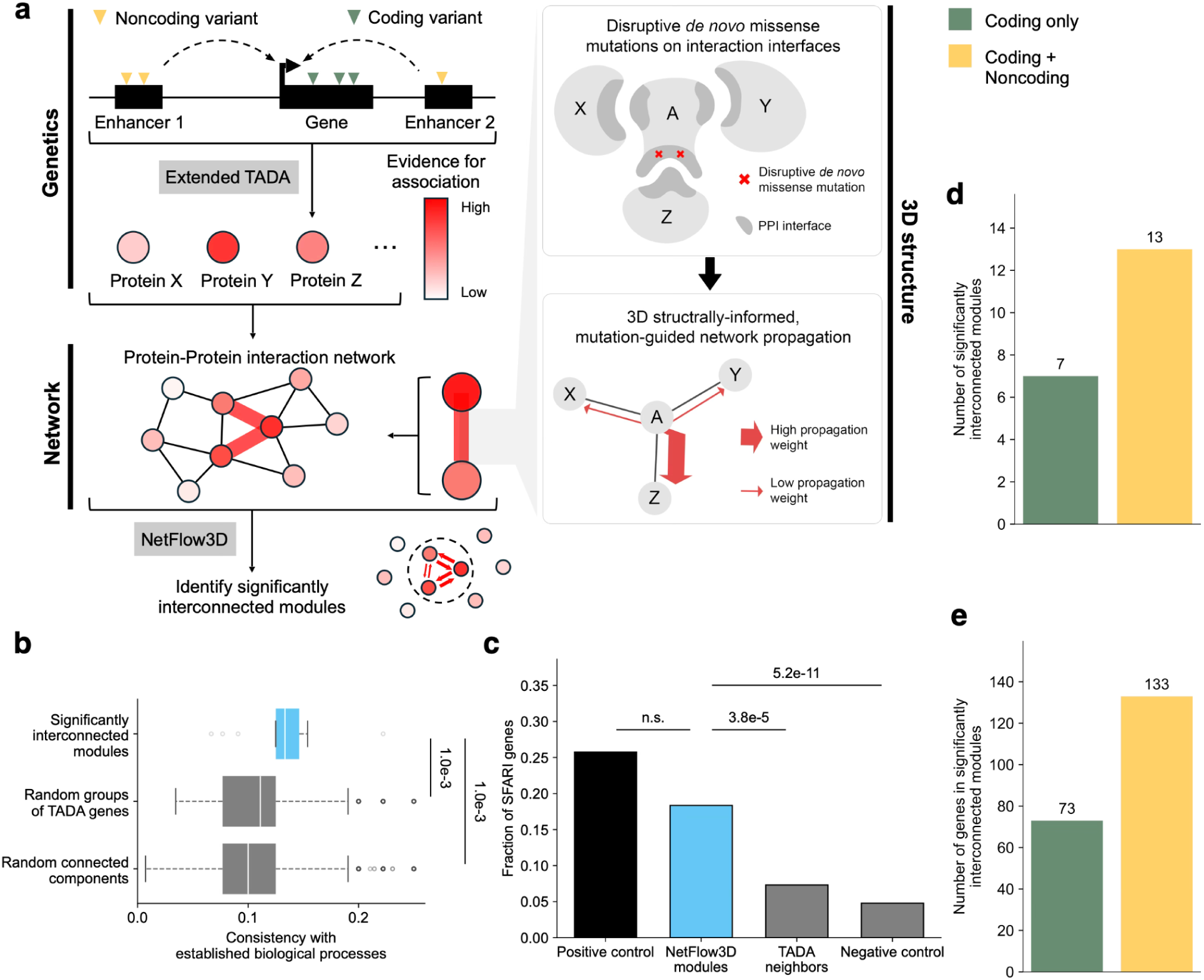
Network integration of coding and noncoding association evidence enhances the identification of ASD-relevant significantly interconnected modules. (**a**) Schematic overview of the multi-layer integration framework: Coding and noncoding association evidence are first integrated at gene level using the extended TADA mode; Gene-level association evidence is then propagated through NetFlow3D, a 3D structurally-informed protein–protein interaction (PPI) network framework, to identify significantly interconnected modules. NetFlow3D incorporates 3D protein structural information by assigning higher propagation weights to protein interactions whose interfaces harbor disruptive *de novo* missense mutations observed in probands. (**b**) Significantly interconnected modules identified by NetFlow3D (n = 13 modules) exhibit greater consistency with established biological processes than expected by chance. For each module, consistency is quantified as the maximum Jaccard index between its member genes and Gene Ontology (GO) Biological Process gene sets (Supplementary Notes). (**c**) A substantial fraction of SFARI-curated ASD genes fall within the identified NetFlow3D modules. Positive control: Additional ASD-associated genes identified by the extended TADA model after incorporating noncoding enhancer mutations (n = 66). NetFlow3D modules excluding TADA genes (n=104). We reasoned that the fraction of NetFlow3D additional genes that are SFARI genes should be similar to that for TADA additional genes, if the NetFlow3D additional genes play a role in ASD. As negative controls, we evaluated first-degree neighbors of extended TADA-associated genes in the PPI network (TADA gene neighbors, n=1,656) and all protein-coding genes (All genes, n=18,128). P values were calculated using two-sided Z-tests for differences between binomial proportions. (**d**) Number of significantly interconnected modules identified using coding-only association evidence (n=7) or the integrated coding and noncoding association evidence (n=13). (**e**) Total number of genes contained within significantly interconnected modules identified using coding-only association evidence (n=73) or integrated coding and noncoding association evidence (n=133).

As a result, NetFlow3D identified 13 significantly interconnected modules (Supplementary Table 10). These modules exhibit greater consistency with Gene Ontology^29^ (GO) biological processes than either random sets of ASD-associated genes from TADA or randomly selected connected components from the PPI network matched in size and number (Fig. 3b). Moreover, these modules are significantly enriched for SFARI-curated ASD genes even after excluding ASD-associated genes identified by the extended TADA model (Fig. 3c). Importantly, this enrichment substantially exceeds that observed among first-degree neighbors of TADA genes in the PPI network, demonstrating that this enrichment is not merely attributable to simple network proximity to known ASD-associated genes. Finally, although incorporating noncoding enhancer mutations into the extended TADA model increased the number of ASD-associated genes by 36% (Fig. 2b), this gain in gene-level association evidence translated into a substantially larger impact at the network level, nearly doubling the number of significantly interconnected modules identified (Fig. 3d-e).

These modules span several major functional categories, including neuronal and synaptic function, neurodevelopmental processes, and transcriptional regulation (Fig. 4; Supplementary Table 11). A prominent category focuses on neuronal and synaptic function, including modules centered on axon guidance and synaptic transmission, consistent with extensive evidence implicating synaptic dysfunction and aberrant neuronal connectivity as central mechanisms underlying ASD pathogenesis^30–32^. Modules related to transcriptional regulation and chromatin remodeling are also prominent, consistent with their broadly reported roles in ASD^32–34^. Importantly, although most of these modules are anchored by one or a few established ASD-associated genes, many could only be identified after incorporating additional noncoding association evidence from enhancer mutations. Notable examples include those involved in system development, developmental transcriptional regulation, and circadian rhythm. These findings suggest that the context-dependent activity of enhancers may link broadly acting developmental programs to ASD risk through enhancer disruption in brain-relevant cellular contexts.

**Fig. 4.**
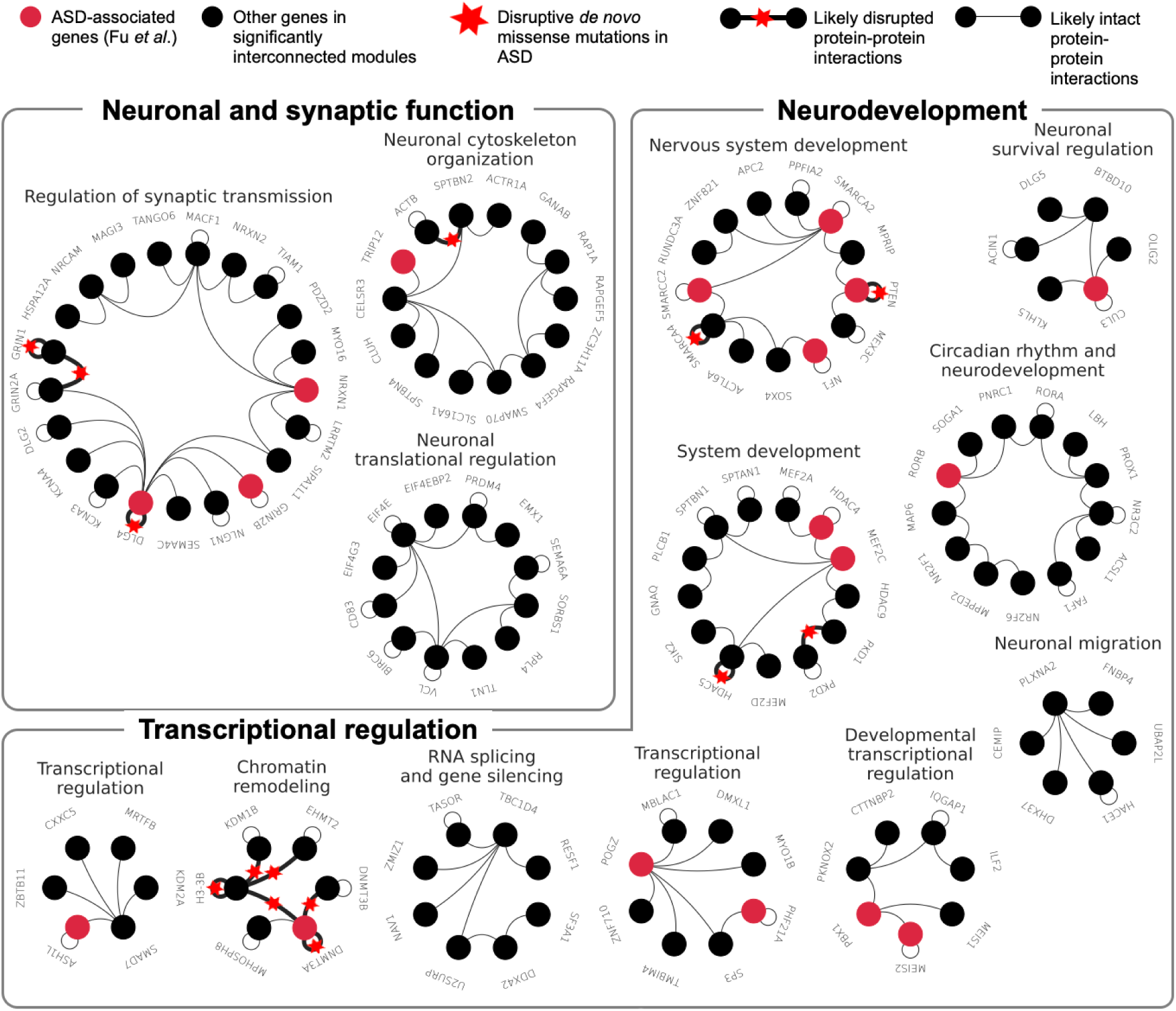
Overview of significantly interconnected modules identified by NetFlow3D. The 13 identified modules span three major functional categories, including neuronal and synaptic function, neurodevelopmental processes, and transcriptional regulation. Although most modules are anchored by one or a few known ASD-associated genes^2^ (red nodes), many were identified only after incorporating additional noncoding association evidence from enhancer mutations.

### Experimental validation of prioritized noncoding enhancer mutations

To test the functional impact of noncoding enhancer mutations, we selected two representative examples illustrating complementary scenarios. The first involves a well-established ASD-associated gene identified by TADA, whereas the second involves a gene that does not reach gene-level significance in TADA but is prioritized through a significantly interconnected module identified by NetFlow3D.

*TCF4* is a well-established ASD-associated gene in both the coding-only (FDR = 1.8×10^−3^) and the extended TADA analysis incorporating noncoding enhancer mutations (FDR = 2.1×10^−5^). It encodes a transcription factor that regulates neuronal differentiation programs (Fig. 5a). Although *TCF4* gene is actively transcribed across cerebral cortex, microglia, and astrocytes, we focused on a candidate enhancer linked to *TCF4* that exhibits strong divergent transcription specifically in the cerebral cortex, with little or no transcription in microglia or astrocytes (Fig. 5b). We evaluated the regulatory consequences of an inherited variant (chr18:55459034:T>A) located within this enhancer, transmitted from an unaffected parent in a Simons Simplex Collection (SSC) family.

**Fig. 5.**
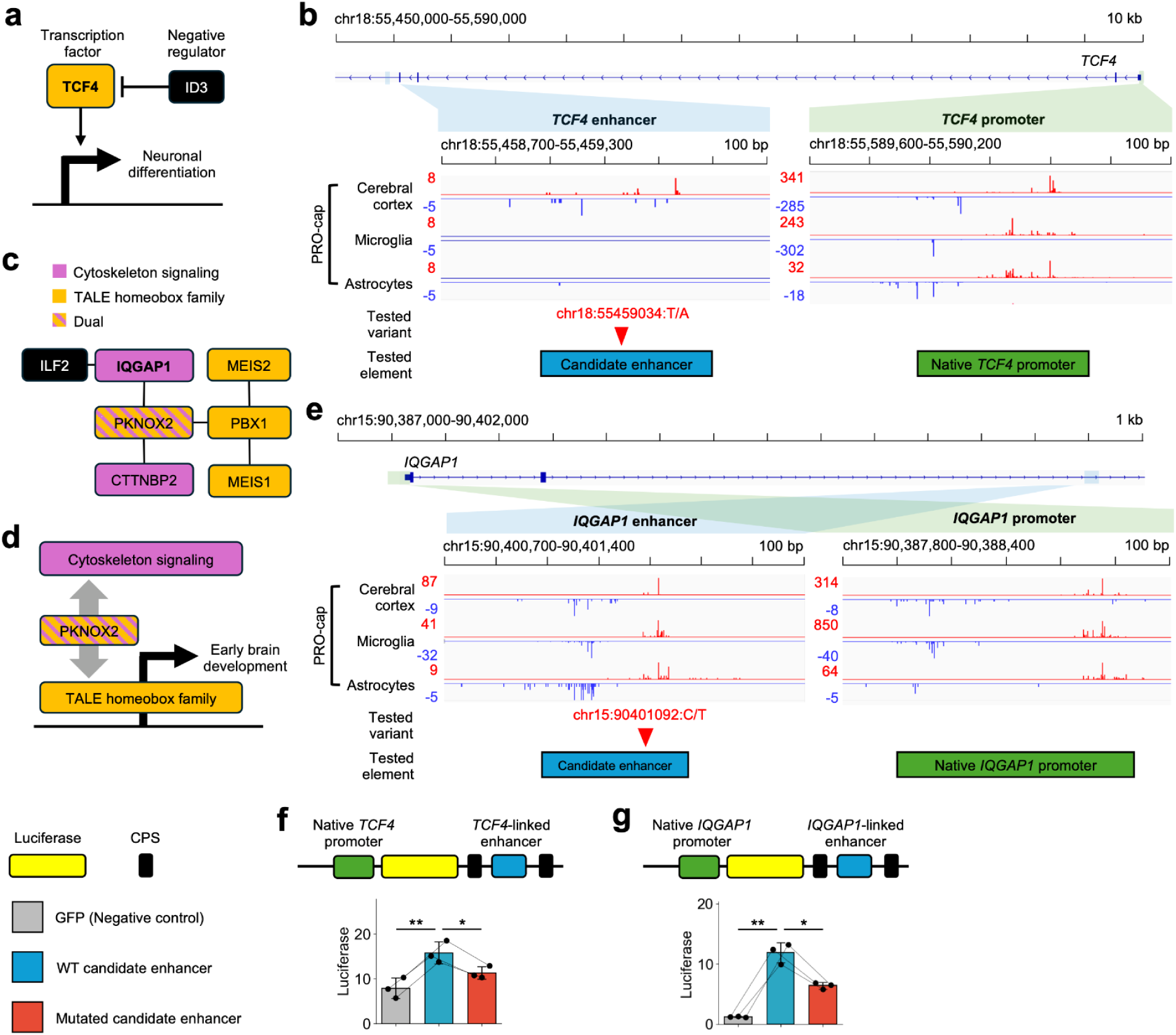
Experimental validation of prioritized noncoding enhancer mutations. (**a**) Schematic illustrating the role of TCF4 as a transcription factor regulating neuronal differentiation. (**b**) Genome browser view of the *TCF4* locus. PRO-cap signals in cerebral cortex, microglia, and astrocytes are shown for a candidate enhancer and the native *TCF4* promoter. The inherited variant (chr18:55,459,034:T>A) residing within the candidate enhancer, which was subsequently evaluated by luciferase reporter assays, is indicated. (**c**) The significantly interconnected module identified by NetFlow3D containing IQGAP1. Proteins are colored according to their functional category: cytoskeleton signaling (pink), TALE homeobox transcription factors (yellow), or both (striped). (**d**) Schematic summarizing the functional organization of the IQGAP1 module. TALE homeobox transcriptional regulators implicated in early brain development are connected to cytoskeleton signaling proteins through the bridging factor PKNOX2, which has been implicated in nuclear export and cytoskeletal interactions^38^. (**e**) Genome browser view of the *IQGAP1* locus. The inherited variant (chr15:90,401,092:C>T) within the candidate enhancer, which was subsequently evaluated by luciferase reporter assays, is indicated. (**f-g**) Luciferase reporter assays testing the activity of *TCF4*-linked (**f**) and *IQGAP1*-linked (**g**) candidate enhancers using their native promoters. Wild-type (WT) candidate enhancers significantly increased reporter activity relative to the corresponding negative control constructs, whereas introduction of prioritized inherited variants into the candidate enhancers significantly reduced enhancer activity. Individual biological replicates (n = 3) are shown as dots connected by gray lines. Statistical significance was assessed using two-sided paired Student’s t-tests. P < 0.05 (*), P < 0.01 (**).

As a complementary scenario, we examined *IQGAP1*, a gene that showed nominal association evidence in TADA (P = 2.6×10^−2^) but did not reach significance after multiple-testing correction (FDR = 0.40). Despite the lack of gene-level significance, IQGAP1 was prioritized through a significantly interconnected module identified by NetFlow3D that contains several proteins encoded by established ASD-associated genes, including MEIS2 and PBX1^2^, as well as the SFARI-curated ASD genes ILF2 and CTTNBP2^23^ (Fig. 5c). This module comprises two functionally coherent groups: the TALE homeobox transcriptional regulators MEIS1, MEIS2, PBX1, and PKNOX2, which are implicated in cell fate specification and differentiation during early brain development^35^, and the cytoskeletal regulators IQGAP1 and CTTNBP2, which are involved in neuronal morphogenesis and synaptic organization^36,37^ (Fig. 5d). PKNOX2 occupies the central bridging position between these two functional groups, consistent with its reported involvement in nuclear export and cytoskeletal interactions^38^. *IQGAP1* is also actively transcribed across the cerebral cortex, microglia, and astrocytes (Fig. 5e). In contrast to the cerebral cortex-specific candidate enhancer examined for *TCF4*, we focused on a candidate enhancer linked to *IQGAP1* that exhibits robust divergent transcription across all three brain contexts, indicative of broader regulatory activity in the brain (Fig. 5e). We then evaluated the regulatory consequences of an inherited enhancer variant (chr15:90401092:C>T) located within this enhancer, which was also inherited from an unaffected parent in an SSC family.

As a result, both the *TCF4*- and *IQGAP1*-linked candidate enhancers exhibited robust enhancer activity, whereas introduction of the corresponding variants significantly reduced this activity, demonstrating measurable regulatory effects (Fig. 5f–g; Supplementary Table 12). Importantly, unlike conventional reporter assays that often employ heterologous or minimal promoters, we used a luciferase reporter system that pairs each candidate enhancer with its native target promoter sequence^39^, enabling a more physiologically relevant assessment of enhancer–promoter compatibility and regulatory activity. Both variants are also present in unaffected siblings, consistent with incomplete penetrance rather than deterministic pathogenicity, suggesting that their individual contribution to ASD liability is modest. This observation is consistent with the estimated overall impact of inherited variants, as well as with the expectation that even damaging coding variants are incompletely penetrant^2,3^.

## Discussion

We demonstrate that *de novo* ASD mutations are significantly enriched within transcriptionally active enhancer elements in the brain. Prior negative results in studies of rare noncoding variation probably reflect misclassification of regulatory elements, which would limit power^6,7^. By leveraging nascent transcriptome-based enhancer maps produced by PRO-cap, we establish noncoding enhancer mutations as a meaningful variant class in ASD.

Moreover, beyond expanding the spectrum of ASD-associated variant classes, our work introduces a gene-centric integration of coding and noncoding variant classes to enhance ASD gene discovery. To accomplish this goal, we build upon an established model, TADA^2,15^, which combines information for association from exonic *de novo* and inherited variants of different functional classes by estimating category-specific relative risks and integrating them into a unified gene-level likelihood model. We extend the TADA model to accommodate rare noncoding variation in active enhancers. Because active enhancers are cell-type specific, the model also anchors the associated genes within certain cell types.

We then build a framework to integrate gene-level association signals through a 3D structurally-informed protein-protein interaction network propagation model^40^ to enhance biological interpretability. Structure-guided network propagation resolves gene-level associations into significantly interconnected modules that exhibit greater concordance with established biological processes. This framework also reveals convergence of diverse variant classes onto shared molecular mechanisms, including neuronal and synaptic function, transcription regulation, developmental pathways, and circadian rhythm regulation.

While many of our results are consistent with current theories of the neurobiology of ASD^20,32,41,42^, some are novel. For example, most genetic studies place the neurobiology of ASD firmly in neurons, based on the strong enrichment of expressed ASD-associated genes in this general cell type. Our results are consistent with those findings, but additionally implicate active enhancers in astrocytes, which hold more *de novo* rare variants than expected by chance. A growing body of neurobiological evidence further supports a role for astrocytes in ASD. For example, alteration of synaptic function writ large is a critical player in ASD, based on both the genetic and neurobiological results^32,43^. The role of astrocytes in synaptic plasticity is now well established^44–46^. Atypical social behavior is one of the hallmarks of ASD. A recent study has shown that astrocytes play a role in social behavior by being sensitive to and exerting control over neuropeptide levels, such as oxytocin^47–49^. Anxiety, often exaggerated in individuals with ASD^50^, has been traced in part to a neural circuit involving the basolateral amygdala, and in which astrocytes play a key role in encoding anxiety states^51^. Astrocytes also play roles in stabilizing brain circuits^52^, control over neuronal activity^53^, excitatory-inhibitory balance^54^, among others with natural ties to ASD neurobiology.

These observations do not, on their own, explain why ASD-associated genes are more likely to be expressed in neurons than in astrocytes. First, gene expression studies might have failed to capture the full range of astrocyte expression. Most studies of human gene expression assess early/mid fetal brain tissue or adult tissue. Astrogliogenesis initiates in the early/mid fetal period^55^, but it continues in waves during the late fetal and post-natal periods. Furthermore, gene expression in astrocytes is known to be highly responsive to environmental conditions^56,57^, which would include conditions of surrounding neuronal and non-neuronal cells. Thus, the gene expression profiles of these critical periods for ASD are not well captured, and perhaps a larger fraction of ASD-associated genes are expressed therein. An alternative, however, seems more plausible: higher enrichment in one cell type does not obviate the importance of other cell types with lower enrichment. Highlighting the cell type with greatest enrichment is parsimonious, but this parsimony defies the reality of the developing brain with interacting and complementary cell types. In other words, neurons and astrocytes – as well as other cell types – working together are essential for typical neurodevelopment, and altering the expression of ASD-associated genes in astrocytes likely impacts propensity for ASD.

Several limitations warrant consideration. Enhancer–gene linking remains an area of ongoing methodological development, and future improvements in chromatin conformation mapping and single-cell regulatory atlases will refine attribution of regulatory variants to specific genes. As whole-genome sequencing cohorts continue to expand and functional genomic resources grow in resolution and cell-type specificity, the power and precision of our methods are expected to increase, as will likely the role played by rare noncoding variation in ASD.

## Methods

### Whole-genome sequencing and variant calling

A total of 5,882 families with both biological parents that passed the identity check were utilized for downstream processing, including 2,384 families from Simons Simplex Collection (SSC), 3,063 families from Simons Foundation Powering Autism Research for Knowledge (SPARK), and 435 families from the UCSF STAR Center. All individual-level data used in this study had been de-identified by the original data providers prior to access and analysis by the study team. Samples were sequenced with an average coverage of 30-35X. Reads were aligned to the GRCh38 reference genome, and variants were detected and jointly called following GATK best practices^58^. A previously described *de novo* detection method^7^ was applied to identify the high quality *de novo* mutations. Siblings at risk for ASD were excluded from downstream analyses based on information obtained from SPARK Collection Version 5.

### Variant annotation and rare variant filtering

Variants were annotated using Variant Effect Predictor (VEP v115)^59^, including consequence annotations, CADD scores^60^, REVEL scores^61^, MPC scores^62^, and allele frequencies from gnomAD v4.0 genomes^63,64^. For evolutionary conservation and deleteriousness metrics, we used VEP plugins and custom annotation files obtained from the UCSC Genome Browser^65^. phyloP^66^ and phastCons^67^ scores were extracted from the UCSC Genome Browser bigWig tracks “hg38.phyloP100way.bw” and “hg38.phastCons100way.bw”, respectively. For variants spanning multiple bases, the maximum score across all overlapping bases was used as the representative conservation score. Variants with any non-zero allele frequency in gnomAD v4.0 were excluded to restrict analyses to rare variants absent from the general population.

### Definition of damaging variants

#### Damaging coding variants

Coding variants were defined as variants annotated by VEP to protein-coding transcripts (BIOTYPE = protein_coding). To obtain MPC scores, variants were lifted over from GRCh38 to GRCh37 (hg19) using Picard LiftoverVcf^68^ and annotated with the VEP MPC plugin under the GRCh37 reference. For variants annotated to multiple transcripts, the maximum MPC score was assigned as the variant-level MPC score. The resulting MPC annotations were then mapped back to the corresponding GRCh38 coding variants for downstream analyses. Damaging coding variants included those with VEP consequences of “frameshift variant”, “splice acceptor variant”, “splice donor variant”, “stop gained”, “start lost”, “inframe deletion”, “inframe insertion”, “protein altering variant”, as well as missense variants classified as misB (MPC≥2) or misA (1 ≤ MPC < 2), following the coding variant categorization scheme used in Fu et al^2^.

#### Damaging noncoding variants

Variants not classified as damaging coding variants were considered for noncoding analysis. Damaging noncoding variants were defined using variant-type-specific criteria: single-nucleotide variants (SNVs) with CADD scores ≥ 12 were considered damaging, whereas insertions and deletions (indels) were considered damaging if the maximum phyloP score across affected bases was ≥ 2 or the maximum phastCons score across affected bases was ≥ 0.5.

### Identification of active enhancer elements from bulk PRO-cap data

We used PRO-cap libraries to identify candidate regulatory elements. PRO-cap libraries from cerebral cortex, cerebellum, astrocytes, and LUHMES cells were generated in our laboratory and have been deposited in ENCODE under accession ENCSR675RBN, ENCSR915VCN, ENCSR062QYF, ENCSR516KII, and ENCSR796JNK. Microglia PRO-cap libraries were generated in-house using the same protocol described in our Enhancer Atlas study^69^. Biological replicates were merged prior to peak calling. Strand-specific active transcription initiation sites and peak regions were identified from the merged PRO-cap bigWig tracks using PINTS (v1.1.15)^13^. Peak region boundaries were subsequently extended by 200 bp using the PINTS boundary extender, and overlapping TREs were merged. The resulting elements were then classified as proximal or distal according to their distance from annotated transcription start sites based on GENCODE v43 coding transcript annotations. Elements within ±1 kb of a transcription start site were defined as proximal, whereas those outside this window were defined as distal and considered active enhancers.

### Cell-type deconvolution of enhancer activity in bulk cerebral cortex

We used the multimodal deconvolution framework DeepDETAILS^19^ to resolve bulk PRO-cap signals in the cerebral cortex into cell-type-specific profiles. We obtained single-nucleus ATAC-seq (snATAC-seq) data generated by the Sestan laboratory as part of the BrainVar project from a frontal cortex sample of a female donor in her 50s, and consolidated cortical subtypes into six major cell types. Bulk cerebral cortex PRO-cap peak regions, together with snATAC-seq profiles and 4,096-bp peak-region-centered sequence context, were provided as input to DeepDETAILS using default parameters to generate cell-type-resolved PRO-cap profiles. For each cell type, we then fit a two-component Gaussian mixture model to the distribution of log2(CPM) signals across peaks and assign each peak to the component with the highest posterior probability. Peaks assigned to the component with the higher mean were designated as active in that cell type and were used in subsequent cell-type-specific enrichment analyses.

### Extended TADA model

#### Scope of enhancer elements

We focused on brain tissues and cell types whose active enhancers show significant enrichment of *de novo* mutations in ASD probands relative to unaffected siblings, namely cerebral cortex, astrocytes, and microglia (Fig. 1d). The primary analyses were performed using a nonredundant brain enhancer set generated by merging active enhancer elements identified across these three contexts. In addition, we generated cell-type-resolved enhancer sets for excitatory neurons, astrocytes, and microglia. Excitatory neuron enhancers were derived directly from the deconvolution of bulk cerebral cortex PRO-cap data. Astrocyte and microglia enhancer sets were generated by merging their respective deconvolution-derived enhancers from the cerebral cortex with the active enhancers identified directly from the bulk astrocyte and microglia PRO-cap data.

#### Estimation of per-enhancer de novo mutation rates

The per-enhancer mutation rate is fundamental to the TADA calculation. Germline *de novo* mutation rates were obtained from the Roulette framework^70^, which provides context-dependent mutation rate estimates for all possible single-nucleotide substitutions across the human genome. For each enhancer element, we calculated its mutation rate by summing the mutation rates of all possible single-nucleotide substitutions across all base pairs within the element. Element-level mutation rates were subsequently scaled using the global normalization factor provided by Roulette to obtain per-generation *de novo* mutation rates per enhancer. As our association analyses were restricted to rare, damaging variants after applying filtering criteria, we further adjusted element-level mutation rates by a scaling factor reflecting the observed proportion of *de novo* variants retained after rare and damaging filters. This adjustment ensured that expected mutation counts were calibrated to the effective mutation space under our filtering scheme.

#### Computation of enhancer-level Bayes factors

Element-level mutation rates and observed mutation counts were used to compute enhancer-specific Bayes factors under the TADA framework^15^. Calculation of Bayes factors requires specification of a prior on effect size. To be conservative, we set the prior gamma parameter to 5 for *de novo* variants and 1.2 for inherited variants. For *de novo* analyses, Bayes factors less than 1 were truncated to 1 to avoid spurious depletion signals.

#### Gene-level aggregation of enhancer-level Bayes factors

An enhancer was linked to a gene if it was located within ±100 kb of the gene transcription start site (TSS). When an enhancer was linked to multiple genes, its association evidence was distributed among the linked genes using weights inversely proportional to their LOEUF scores^22^, such that genes under stronger evolutionary constraint received proportionally greater weight. This weighting strategy followed the CNV modeling approach previously described in Fu et al.^2^ for distributing association evidence across affected genes. For each gene, the distributed Bayes factors from all linked enhancers were multiplied to obtain the gene-level noncoding Bayes factor.

#### False discovery rate (FDR) and p-value calculation

Enhancer-derived noncoding Bayes factors were combined multiplicatively with coding Bayes factors from the previously published TADA analysis of ASD exome sequencing data^2^ to generate integrated gene-level Bayes factors. Posterior probabilities of association and false discovery rates (FDR) were calculated using the standard TADA Bayesian inference framework^15^.

### 3D structurally-informed PPI network propagation using NetFlow3D

#### Construction of the brain-expressed PPI network

The PPI network was constructed using the high-quality human binary interactome from HINT^71^ (August 2021 release). To ensure relevance to neurodevelopmental processes, the interactome was restricted to genes expressed in the developing human brain. Brain expression data were obtained from ENCODE total RNA-seq datasets derived from human fetal frontal cortex (ENCODE experiment ENCSR000AEY), including samples from one female and one male fetus, both in the second trimester of gestation. Gene expression levels were quantified as transcripts per million (TPM). Genes with TPM ≥ 0.1 in at least one fetal frontal cortex sample were considered expressed and retained. The filtered interactome was represented as an undirected graph G_PPI_=(V_PPI_,E_PPI_), where nodes represent proteins and edges represent physical binary interactions.

#### Initialization of gene-level association signals

Each protein *u* was assigned an initial heat value:

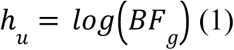

where *BF_g_* denotes the gene-level Bayes factor for gene *g* encoding protein *u*. To prevent the substantially larger WES cohort underlying the coding analysis from disproportionately dominating the initial heat distribution, coding variant counts from Fu et al.^2^ were downsampled to match the effective WGS sample size specifically for network propagation. Coding Bayes factors were then computed from the downsampled variant counts and integrated with noncoding Bayes factors (Supplementary Notes).

### 3D structurally-informed edge weighting

During propagation, proteins in the PPI network exchange heat with their neighbors while retaining a fraction β of their heat at each time step. The remaining 1-β fraction is distributed to neighboring proteins according to edge weights, following the weighted network propagation framework of NetFlow3D^40^. To incorporate the previously observed enrichment of damaging *de novo* missense mutations at three-dimensional (3D) protein interaction interfaces among ASD probands^4^, edge weights were assigned based on the presence of likely disruptive *de novo* missense mutations (MPC>=2 or REVEL>=0.5) mapping to interaction interfaces in ASD probands. Specifically, the weight assigned to the edge between proteins i and j was defined as:

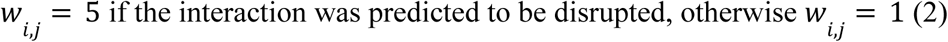

The 5:1 interface weighting scheme was motivated by prior experimental evidence showing that known disease mutations in the Human Gene Mutation Database (HGMD) located at protein–protein interaction interfaces disrupt interactions at a rate of 70.6%, compared to 13.3% for non-interface mutations—corresponding to an approximately fivefold difference^72,73^.

#### Heat diffusion and identification of interconnected modules

We employed a well-established heat diffusion framework adapted from HotNet2^27^. Briefly, once the initial heat for each protein is assigned and the propagation weight along each edge is determined, the model is run until steady state is reached. If a unit of heat is placed on protein *j*, the net heat transferred from protein *j* to protein *i* is given by the (*i*, *j*) entry of the diffusion matrix *F* defined by:

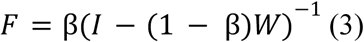

where

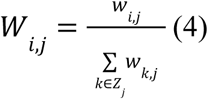

*Z_j_* refers to the neighbors of protein *j*. The initial heat distribution is described by a diagonal matrix *D_h_* where the (*i*, *i*) entry is the amount of heat placed on protein *i*. The exchanged heat matrix *E* is then defined by:

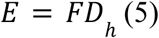

*E*(*i*, *j*) is the net heat transferred from protein *j* to protein *i*, given the initial heat *h_j_* at protein *j*. We constructed a weighted directed graph based on *E*: If *E*(*i*, *j*) > δ, there was a directed edge from protein *j* to protein *i* of weight *E*(*i*, *j*). We then identified strongly connected components in this graph, which we term “interconnected modules”. A strongly connected component *C* in a directed graph is a set of vertices such that for every pair *u*, *v* of vertices in *C* there is a directed path from *u* to *v* and a directed path from *v* to *u*.

#### Parameter determination

(i) Insulating parameter β: We used β = 0. 5, consistent with what was used in NetFlow3D^26^ and HotNet2^27^. (ii) Edge weight threshold δ: The rationale behind selecting a δ is based on the fact that randomized data will typically not yield large interconnected modules. To calibrate δ, we generated 1,000 random undirected graphs *G_random_*. For each replicate, we performed 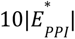 degree-preserving double-edge swaps on *G_PPI_*, where 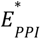 denotes the set of non-self-loop edges in *G_PPI_*. Self-loops were excluded from rewiring and subsequently restored, preserving each protein’s degree. All edge weights were set to one. Initial heat scores were independently permuted across proteins, preserving the overall heat-score distribution. We then applied the aforementioned heat diffusion model to *G_random_* and identified the minimum δ such that all strongly connected components had size ≤ 5. The minimum of these replicate-specific thresholds was adopted as the final δ. Strongly connected components containing more than five proteins were therefore deemed as “prioritized interconnected modules” and retained for downstream analysis.

### Cloning of promoters, enhancers, and mutant constructs for luciferase assays

Native gene promoters and linked enhancers (wild type or mutant) for *TCF4* and *IQGAP1* were cloned into a luciferase reporter system derived from the pDEST-SOLARR-seq vector^39^. Promoter regions were defined as ±60 bp around PRO-cap-identified bidirectional transcription start sites (TSSs) and PCR-amplified from K562 genomic DNA using primers containing 5′ AvrII and 3′ AseI restriction sites. PCR products were purified (QIAGEN, 28104), digested with AvrII (NEB, R0174S) and AseI (NEB, R0526S) in parallel with the pDEST-SOLARR-seq vector (initially containing the MYC promoter), gel-purified (QIAGEN, 28704) and ligated using T4 DNA ligase (NEB, M0202S) at 16 °C overnight. Ligation products were transformed into ccdB-resistant competent cells (ThermoFisher, A10460) and plated on LB + ampicillin + chloramphenicol plates. Colonies were screened by miniprep (QIAGEN, 27104) and verified by whole-plasmid sequencing (Eurofins). Enhancer regions were similarly defined as ±60 bp around PRO-cap bidirectional TSSs and PCR-amplified from K562 genomic DNA using primers with Gateway attB1 and attB2 sites extensions. BP recombination reactions were performed with pDONR223 to generate entry clones (pENTRY), which were transformed into TOP10 cells (ThermoFISH, C404010) and selected on LB + spectinomycin plates. Clones were verified by sequencing. Point mutations in enhancer sequences were introduced by site-directed mutagenesis using overlapping primers with corresponding mutations (Phusion polymerase, 18 cycles, 65 °C annealing), followed by DpnI (NEB, R0176S) digestion to remove template plasmids, transformation into TOP10 cells, and sequence verification. Final reporter constructs were generated by LR recombination between promoter-containing pDEST vectors and enhancer-containing pENTRY clones (wild type or mutant). LR products were transformed into TOP10 cells, selected on LB + ampicillin plates, and verified by sequencing. Correct constructs were used for downstream functional assays.

### Luciferase assay for enhancer activity

Validated reporter plasmids were nucleofected into K562 cells to assess enhancer activity towards the corresponding promoter. Briefly, 1 µg of reporter plasmid was co-transfected into 1 × 10^6^ K562 cells with 50 ng of pGL4.75 (containing renilla luciferase, Promega, E6931), as an internal control, using the Lonza Nucleofector IIb system and Lonza Cell Line Nucleofector V kit (Lonza, VCA-1003), following the manufacturer’s protocol. Cells were cultured for 24 hours prior to analysis. Luciferase activity was measured using the Dual-Glo Luciferase Assay System (Promega, E2920) according to the manufacturer’s instructions. Firefly and Renilla luminescence signals were quantified using a Tecan Infinite M1000 plate reader. Enhancer activity was calculated as the ratio of firefly to Renilla luciferase signal. Each construct was tested in three biological replicates, with three technical replicates per experiment.

## Data Availability

All data produced in the present work are contained in the manuscript

## Data availability

Sequencing and phenotype data are hosted by the Simons Foundation for Autism Research Initiative (SFARI) and are available to approved researchers through SFARI Base (https://base.sfari.org/, including CCDG_9000JG_B01_GRM_WGS_2019-03-21, SFARI_SPARK_WGS_1, SFARI_SPARK_WGS_2, SFARI_SPARK_WGS_3, and SFARI_SPARK_WGS_4. KOR data were obtained from the Broad Institute FireCloud/Terra platform under Project ID CCDG_ASD_State_Sanders_Daly_WGS. Supplementary Tables are provided with this paper.

## Code availability

GitHub repository is available at https://github.com/haiyuan-yu-lab/TADA-NetFlow3D.

## Acknowledgments

This work was supported by grants from the National Institutes of Health (nos. R01GM124559, R01GM125639, and R01DK115398 to H.Y.), and grants from the Simons Foundation (nos. 575547 and 893926 to H.Y.). We thank Jaret Lieberth and Abdullah Ozer for providing microglia PRO-cap data for our analyses.

## Author contributions

Conceptualization: H.Y., K.R., B.D, Y.Y.Z.

Methodology: Y.Y.Z., H.Y., K.R., Y.T.Z.

Visualization: Y.Y.Z., Y.T.Z.

Formal analysis: Y.Y.Z., Y.T.Z., J.T, J.S., K.R., H.Y.

Validation: Y.J., H.Y., Y.Y.Z., Y.T.Z.

Data curation: S.S., S.D., K.R., Y.T.Z., Y.Y.Z., S.R.S., M.P., X.P.

Funding acquisition: H.Y.

Supervision: H.Y., K.R., B.D.

Writing – original draft: Y.Y.Z.

Writing – review & editing: K.R., B.D, Y.T.Z., H.Y.

## Reference

1. Iossifov, I., et al. Low load for disruptive mutations in autism genes and their biased transmission. Proc. Natl. Acad. Sci. U. S. A. 112, E5600–7 (2015).

2. Fu, J. M., et al. Rare coding variation provides insight into the genetic architecture and phenotypic context of autism. Nat. Genet. 54, 1320–1331 (2022).

3. Zhou, X., et al. Integrating de novo and inherited variants in 42,607 autism cases identifies mutations in new moderate-risk genes. Nat. Genet. 54, 1305–1319 (2022).

4. Chen, S., et al. An interactome perturbation framework prioritizes damaging missense mutations for developmental disorders. Nat. Genet. 50, 1032–1040 (2018).

5. Chen, S., et al. De novo missense variants disrupting protein–protein interactions affect risk for autism through gene co-expression and protein networks in neuronal cell types. Mol. Autism 11, 76 (2020).

6. Werling, D. M., et al. An analytical framework for whole-genome sequence association studies and its implications for autism spectrum disorder. Nat. Genet. 50, 727–736 (2018).

7. An, J.-Y., et al. Genome-wide de novo risk score implicates promoter variation in autism spectrum disorder. Science 362, (2018).

8. Andersson, R., et al. An atlas of active enhancers across human cell types and tissues. Nature 507, 455–461 (2014).

9. Tippens, N. D., et al. Transcription imparts architecture, function and logic to enhancer units. Nat. Genet. 52, 1067–1075 (2020).

10. Kwak, H., Fuda, N. J., Core, L. J. & Lis, J. T. Precise maps of RNA polymerase reveal how promoters direct initiation and pausing. Science 339, 950–953 (2013).

11. Core, L. J., et al. Analysis of nascent RNA identifies a unified architecture of initiation regions at mammalian promoters and enhancers. Nat. Genet. 46, 1311–1320 (2014).

12. Tome, J. M., Tippens, N. D. & Lis, J. T. Single-molecule nascent RNA sequencing identifies regulatory domain architecture at promoters and enhancers. Nat. Genet. 50, 1533–1541 (2018).

13. Yao, L., et al. A comparison of experimental assays and analytical methods for genome-wide identification of active enhancers. Nat. Biotechnol. 40, 1056–1065 (2022).

14. Shah, S. R. et al. The regulatory landscape of nascent transcription in human health and disease. bioRxivorg 2025.09.24.676871 (2025) doi:10.1101/2025.09.24.676871.

15. He, X., et al. Integrated model of de novo and inherited genetic variants yields greater power to identify risk genes. PLoS Genet. 9, e1003671 (2013).

16. Fu, J. M., et al. Rare coding variation provides insight into the genetic architecture and phenotypic context of autism. Nat. Genet. 54, 1320–1331 (2022).

17. Wang, D., et al. Comprehensive functional genomic resource and integrative model for the human brain. Science 362, (2018).

18. Amiri, A., et al. Transcriptome and epigenome landscape of human cortical development modeled in organoids. Science 362, (2018).

19. Yao, L. et al. High-resolution reconstruction of cell-type specific transcriptional regulatory processes from bulk sequencing samples. bioRxivorg 2025.04.02.646189 (2025) doi:10.1101/2025.04.02.646189.

20. Satterstrom, F. K., et al. Large-Scale Exome Sequencing Study Implicates Both Developmental and Functional Changes in the Neurobiology of Autism. Cell 180, 568–584.e23 (2020).

21. Willsey, A. J., et al. Coexpression networks implicate human midfetal deep cortical projection neurons in the pathogenesis of autism. Cell 155, 997–1007 (2013).

22. Karczewski, K. J., et al. The mutational constraint spectrum quantified from variation in 141,456 humans. Nature 581, 434–443 (2020).

23. Abrahams, B. S., et al. SFARI Gene 2.0: a community-driven knowledgebase for the autism spectrum disorders (ASDs). Mol. Autism 4, 36 (2013).

24. Chen, S., et al. An interactome perturbation framework prioritizes damaging missense mutations for developmental disorders. Nat. Genet. 50, 1032–1040 (2018).

25. Huang, N., Lee, I., Marcotte, E. M. & Hurles, M. E. Characterising and predicting haploinsufficiency in the human genome. PLoS Genet. 6, e1001154 (2010).

26. Zhang, Y., et al. A multiscale functional map of somatic mutations in cancer integrating protein structure and network topology. Nat. Commun. 16, 975 (2025).

27. Leiserson, M. D. M., et al. Pan-cancer network analysis identifies combinations of rare somatic mutations across pathways and protein complexes. Nat. Genet. 47, 106–114 (2015).

28. Reyna, M. A., Leiserson, M. D. M. & Raphael, B. J. Hierarchical HotNet: identifying hierarchies of altered subnetworks. Bioinformatics 34, i972–i980 (2018).

29. Gene Ontology Consortium. The Gene Ontology resource: enriching a GOld mine. Nucleic Acids Res. 49, D325–D334 (2021).

30. McFadden, K. & Minshew, N. J. Evidence for dysregulation of axonal growth and guidance in the etiology of ASD. Front. Hum. Neurosci. 7, 671 (2013).

31. Bourgeron, T. From the genetic architecture to synaptic plasticity in autism spectrum disorder. Nat. Rev. Neurosci. 16, 551–563 (2015).

32. De Rubeis, S., et al. Synaptic, transcriptional and chromatin genes disrupted in autism. Nature 515, 209–215 (2014).

33. Gandal, M. J., et al. Broad transcriptomic dysregulation occurs across the cerebral cortex in ASD. Nature 611, 532–539 (2022).

34. Kwan, K. Y. Transcriptional dysregulation of neocortical circuit assembly in ASD. Int. Rev. Neurobiol. 113, 167–205 (2013).

35. Schulte, D. & Frank, D. TALE transcription factors during early development of the vertebrate brain and eye: Tale Proteins in Brain and Eye Development. Dev. Dyn. 243, 99–116 (2014).

36. Jausoro, I., Mestres, I., Remedi, M., Sanchez, M. & Cáceres, A. IQGAP1: A microtubule-microfilament scaffolding protein with multiple roles in nerve cell development and synaptic plasticity. Histol. Histopathol. 27, 1385–1394 (2012).

37. Chen, Y.-K., Chen, C.-Y., Hu, H.-T. & Hsueh, Y.-P. CTTNBP2, but not CTTNBP2NL, regulates dendritic spinogenesis and synaptic distribution of the striatin-PP2A complex. Mol. Biol. Cell 23, 4383–4392 (2012).

38. Haller, K., Rambaldi, I., Daniels, E. & Featherstone, M. Subcellular localization of multiple PREP2 isoforms is regulated by actin, tubulin, and nuclear export. J. Biol. Chem. 279, 49384–49394 (2004).

39. Paramo, M. I., et al. Dual promoter-enhancer activities reflect a unified regulatory logic. Nat. Commun. 17, (2026).

40. Zhang, Y. et al. A multiscale functional map of somatic mutations in cancer integrating protein structure and network topology. bioRxiv 2023.03.06.531441 (2023) doi:10.1101/2023.03.06.531441.

41. Eyring, K. W. & Geschwind, D. H. Three decades of ASD genetics: building a foundation for neurobiological understanding and treatment. Hum. Mol. Genet. 30, R236–R244 (2021).

42. Wilfert, A. B., et al. Recent ultra-rare inherited variants implicate new autism candidate risk genes. Nat. Genet. 53, 1125–1134 (2021).

43. Nakai, N., Takumi, T., Nakai, J. & Sato, M. Common defects of spine dynamics and circuit function in neurodevelopmental disorders: A systematic review of findings from in vivo optical imaging of mouse models. Front. Neurosci. 12, 412 (2018).

44. De Pittà, M., Brunel, N. & Volterra, A. Astrocytes: Orchestrating synaptic plasticity? Neuroscience 323, 43–61 (2016).

45. Petrelli, F., et al. Dysfunction of homeostatic control of dopamine by astrocytes in the developing prefrontal cortex leads to cognitive impairments. Mol. Psychiatry 25, 732–749 (2020).

46. Allen, N. J. & Lyons, D. A. Glia as architects of central nervous system formation and function. Science 362, 181–185 (2018).

47. Selles, M. C., et al. Astrocytes mediate a positive feedback loop for oxytocin. bioRxivorg (2026) doi:10.64898/2026.02.02.699227.

48. Chen, A. B., et al. Norepinephrine changes behavioral state through astroglial purinergic signaling. Science 388, 769–775 (2025).

49. Chung, E. N., et al. Psychedelic control of neuroimmune interactions governing fear. Nature 641, 1276–1286 (2025).

50. Conner, C. M., White, S. W., Scahill, L. & Mazefsky, C. A. The role of emotion regulation and core autism symptoms in the experience of anxiety in autism. Autism 24, 931–940 (2020).

51. Ghenissa, O., et al. Basolateral amygdala astrocytes encode anxiety states. Neuron https://doi.org/10.1016/j.neuron.2026.02.038 (2026) doi:10.1016/j.neuron.2026.02.038.

52. Sancho, L., et al. Astrocyte CCN1 stabilizes neural circuits in the adult brain. Nature 649, 948–958 (2026).

53. Guttenplan, K. A., et al. GPCR signaling gates astrocyte responsiveness to neurotransmitters and control of neuronal activity. Science 388, 763–768 (2025).

54. Nguyen, A. Q., et al. Astrocytic ephrin-B1 controls excitatory-inhibitory balance in developing hippocampus. J. Neurosci. 40, 6854–6871 (2020).

55. Clavreul, S., Dumas, L. & Loulier, K. Astrocyte development in the cerebral cortex: Complexity of their origin, genesis, and maturation. Front. Neurosci. 16, 916055 (2022).

56. Rickelton, K., Babbitt, C. C. & Babbitt, C. Exploring the expanded role of astrocytes in primate brain evolution via changes in gene expression. Brain Behav. Evol. 100, 200–208 (2025).

57. Khakh, B. S. On astrocyte-neuron interactions: Broad insights from the striatum. Neuron 113, 3079–3107 (2025).

58. Van Der Auwera, G. A. & O’Connor, B. D. Genomics in the Cloud: Using Docker, Gatk, and Wdl in Terra. (O’Reilly Media, 2020).

59. McLaren, W., et al. The Ensembl Variant Effect Predictor. Genome Biol. 17, 122 (2016).

60. Schubach, M., Maass, T., Nazaretyan, L., Röner, S. & Kircher, M. CADD v1.7: using protein language models, regulatory CNNs and other nucleotide-level scores to improve genome-wide variant predictions. Nucleic Acids Res. 52, D1143–D1154 (2024).

61. Ioannidis, N. M., et al. REVEL: An ensemble method for predicting the pathogenicity of rare missense variants. Am. J. Hum. Genet. 99, 877–885 (2016).

62. Chao, K. R., et al. The landscape of regional missense mutational intolerance quantified from 125,748 exomes. bioRxivorg (2024) doi:10.1101/2024.04.11.588920.

63. Chen, S., et al. A genomic mutational constraint map using variation in 76,156 human genomes. Nature 625, 92–100 (2024).

64. Guez, J., et al. Integrating 730,947 exome sequences with clinical literature improves gene discovery. medRxiv (2026) doi:10.64898/2026.03.23.26349081.

65. Casper, J., et al. The UCSC Genome Browser database: 2026 update. Nucleic Acids Res. 54, D1331–D1335 (2026).

66. Pollard, K. S., Hubisz, M. J., Rosenbloom, K. R. & Siepel, A. Detection of nonneutral substitution rates on mammalian phylogenies. Genome Res. 20, 110–121 (2010).

67. Siepel, A., et al. Evolutionarily conserved elements in vertebrate, insect, worm, and yeast genomes. Genome Res. 15, 1034–1050 (2005).

68. *Picard: A Set of Command Line Tools (in Java) for Manipulating High-Throughput Sequencing (HTS) Data and Formats such as SAM/BAM/CRAM and VCF*. (Github).

69. Shah, S. R., et al. The nascent transcriptome delineates the regulatory landscape in human health and disease. bioRxivorg (2026) doi:10.1101/2025.09.24.676871.

70. Seplyarskiy, V., et al. A mutation rate model at the basepair resolution identifies the mutagenic effect of polymerase III transcription. Nat. Genet. 55, 2235–2242 (2023).

71. Das, J. & Yu, H. HINT: High-quality protein interactomes and their applications in understanding human disease. BMC Syst. Biol. 6, 92 (2012).

72. Chen, S., et al. A full-proteome, interaction-specific characterization of mutational hotspots across human cancers. Genome Res. 32, 135–149 (2022).

73. Sahni, N., et al. Widespread macromolecular interaction perturbations in human genetic disorders. Cell 161, 647–660 (2015).

