## Supplement for "Rare noncoding variation in transcriptionally active enhancers are associated with autism"

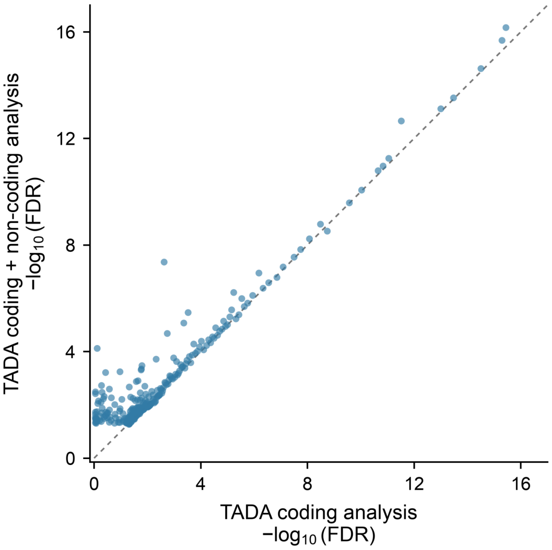


**Supplementary Fig. 1** | **Comparison of gene-level association results from coding and combined coding+noncoding TADA analyses.** Each point represents a gene with FDR $< 0.05$ in either analysis. The x and y axes show $-\log_{10}$-transformed FDR values from the coding and combined coding+noncoding analyses, respectively. The dashed diagonal line indicates equal FDR values; points above the line have lower FDR values in the combined analysis. Of the 251 genes meeting the selection criterion, 244 are shown; seven genes with FDR reported as zero in either analysis were omitted because their $-\log_{10}$-transformed values are not finite.

### Supplementary Notes

#### Downsampling coding variant counts to match noncoding cohort size

To avoid potential biases in downstream network propagation arising from difference in cohort sizes, we downsampled gene-level coding variant counts from the larger whole-exome sequencing (WES) cohort reported by Fu et al.[1] to match the corresponding whole-genome sequencing (WGS) cohort size used for noncoding analyses. Without this adjustment, coding association evidence derived from the larger WES cohort could disproportionately influence network propagation simply because of the larger underlying sample size, potentially obscuring the contribution of noncoding association evidence.

We downsampled the aggregated gene-level variant counts using binomial thinning. For each gene and variant class, an observed variant count $x$ in the original cohort was downsampled as

$$x_{down} \sim Binomial(x, p),$$

where

$$p = \frac{n_{target}}{n_{original}},$$

and $n_{original}$ and $n_{target}$ denote the sample sizes of the original WES cohort and the corresponding target WGS cohort, respectively. This procedure independently retains each observed variant with probability $p$, thereby approximating the variant counts that would be obtained by randomly subsampling the original cohort to the target sample size. To account for stochastic variation introduced by downsampling, the procedure was repeated 1,000 times, with Bayes factors independently estimated for each replicate. The mean log-transformed Bayes factor across replicates was then used as input for subsequent NetFlow3D analysis.

#### Assessing consistency with established biological processes for NetFlow3D-identified modules

To assess whether the significantly interconnected modules identified by NetFlow3D exhibited greater consistency with established biological processes than expected by chance, we quantified the consistency of each module as the maximum Jaccard index between its member genes and Gene Ontology (GO) Biological Process gene sets. The observed values were compared with those obtained from two control models: (i) random groups of ASD-associated genes identified by the extended TADA model and (ii) randomly selected connected components from the PPI network. For each control model, 1,000 permutations were performed, with each permutation matching both the number of observed modules ($n = 13$) and their respective sizes. Statistical significance was assessed by comparing the observed mean maximum Jaccard index across the 13 observed modules with the empirical null distribution of the corresponding means under each control model.

**Reference:**


1. Fu, J. M. *et al.* Rare coding variation provides insight into the genetic architecture and phenotypic context of autism. *Nat. Genet.* **54**, 1320–1331 (2022).
